# Extreme dengue epidemics and thermal conditions: Characterizing and predicting Brazil’s exceptional 2024 outbreak using machine learning

**DOI:** 10.64898/2026.12.23.26371370

**Authors:** Enrique C. Gabrick, Maíra Aguiar

## Abstract

**Background:** The exceptional dengue epidemic in Brazil in 2024 raises important questions about the role of temperature in extreme outbreaks and whether climate information can improve dengue prediction. We investigated the thermal conditions associated with extreme dengue activity and assessed whether temperature indicators could improve short-term predictions.

**Methods:** We analyzed weekly dengue incidence across Brazil’s 27 federative units from 2010 to 2024, identified extreme dengue episodes, and examined their association with temperature conditions. We then compared three modeling approaches – Random Forest, XGBoost, and spline-based additive regression – using recent dengue incidence alone or combined with temperature indicators. Models were trained on 2010–2023 data and evaluated using one-week-ahead predictions for 2024.

**Results:** Extreme dengue weeks generally occurred under warmer-than-usual conditions, particularly when minimum temperatures were higher than their historical averages. A 1 *^◦^*C increase in the minimum temperature anomaly was associated with 83.6% higher odds of an extreme dengue week. Other temperature indicators also showed positive associations, and warmer-than-usual conditions remained more common during extreme weeks when comparisons were restricted to the same calendar month. In exploratory comparisons, including temperature indicators reduced prediction errors in 18–21 of the 27 states, depending on the modeling approach.

**Conclusions:** Warmer-than-usual temperatures, particularly higher minimum temperatures, are associated with extreme dengue activity in Brazil. Although temperature indicators improve short-term dengue predictions in some regions, these indicators alone are not enough to improve the forecasting of exceptional magnitudes in regions without previous extreme events. These findings highlight both the potential and the limitations of temperature-based dengue forecasting.

## 1 Introduction

Dengue is a major mosquito-borne viral disease and a growing public health challenge in tropical and subtropical regions [1]. Its transmission is strongly influenced by temperature, which affects mosquito development, survival, biting rates, and viral extrinsic incubation [2–4]. These processes may respond nonlinearly to temperature, with transmission potential increasing within favorable thermal ranges and declining beyond physiological limits [5–7]. Consistent with this, a multi-country analysis found peak dengue incidence around 27.8 *^◦^*C, emphasizing the importance of temperature conditions favorable to transmission [8].

Beyond its direct effects on mosquito and viral biology, climate variability influences dengue dynamics across temporal and spatial scales [9]. Temperature, precipitation, and humidity are associated with dengue incidence, although their relative importance and temporal effects vary across regions [10]. These associations may involve delayed responses related to mosquito development, viral incubation, and transmission [3, 11]. Temperature anomalies may also synchronize dengue epidemics across geographically distant regions, highlighting the role of large-scale climate variability in epidemic dynamics [12–14].

In Brazil, dengue expansion has been associated with the interplay between climatic suitability, urbanization, population density, and connectivity between cities [15]. More recently, prolonged thermal anomalies, prior dengue circulation, and urbanization were identified as important factors associated with the intensification and geographical expansion of dengue incidence across microregions [16]. Together, these findings suggest that climate variability can influence both transmission intensity in endemic areas and the emergence of transmission in previously less affected regions.

However, climatic conditions alone do not determine dengue outbreak occurrence or magnitude [17, 18]. Population immunity, serotype dynamics, human mobility, urbanization, land use, and vector-control interventions can interact with environmental drivers and modify climate–dengue relationships [19–21]. Identifying climate-related indicators that consistently capture favorable transmission conditions therefore remains a challenge. In this context, Gabrick et al. [12] showed that climatic anomalies increase the number of days with temperatures suitable for dengue transmission and that the frequency of these days is associated with outbreak synchronization across municipalities in southern Brazil. Their broader cross-state analysis further indicated that climate consistently amplifies synchronization, while its role in initiating synchronized dynamics varies across regional climatic regimes. These findings highlight the potential of climate indicators to capture epidemic dynamics beyond local incidence patterns.

These relationships have motivated the development of statistical approaches for dengue forecasting [22], as well as machine-learning methods for predicting vector abundance [23] and dengue incidence [24]. Early warning systems combining meteorological, epidemiological, and socioeconomic variables have demonstrated the predictive value of climate information across spatial and temporal scales [25, 26]. In Brazil, machine-learning applications in multiple cities have shown competitive performance, with climate variables improving predictions in some locations [27]; similar benefits have been reported in forecasting studies in Rio de Janeiro that combine epidemiological and climatic predictors [28]. Evidence from other settings also highlights the contribution of temperature and climate variability to dengue forecasting, although the importance of individual predictors and model performance varies geographically [29, 30]. A recent analysis across Brazil and Panama further highlighted geographical differences in the predictive contribution of environmental and epidemiological indicators, including during the exceptional 2024 epidemic [31]. Overall, these advances demonstrate the potential of climate-informed forecasting while emphasizing that predictive performance depends on geographical context, predictor selection, temporal resolution, and the epidemiological processes represented in the models [32].

An important distinction remains between forecasting dengue incidence and anticipating extreme outbreaks. While much of the forecasting literature focuses on reported case counts, seasonal patterns, or general outbreak occurrence, predicting unusually large epidemics poses a different challenge, as extreme events may involve conditions poorly represented in models trained predominantly on ordinary transmission periods. A recent machine-learning study of the exceptional 2024 dengue epidemic in São Paulo specifically addressed the challenge of forecasting incidence beyond historical levels and explored data augmentation strategies to improve predictive performance under extreme conditions [33]. This is particularly relevant because climate variability can create episodic conditions favorable to vector-borne disease transmission, including in areas with limited previous transmission or large outbreaks [34]. Although recent studies have incorporated extreme-value approaches into dengue risk assessment [35], predicting extreme outbreaks and assessing the transferability of these approaches across epidemiological settings remain open challenges. Whether climate-related indicators can improve predictions during extreme dengue epidemics, beyond their ability to explain or forecast routine incidence fluctuations, therefore warrants further investigation.

The unprecedented dengue epidemic recorded in Brazil in 2024 provides an opportunity to address this question. Brazil experienced its largest recorded epidemic, with more than 6.4 million probable cases and over 4,000 reported deaths [36]. The epidemic also reached areas with historically lower dengue burdens, including municipalities in southern Brazil [37, 38]. Although climatic conditions have been discussed as potential contributors to the 2024 epidemic, it remains unclear whether thermal indicators offer additional predictive information about extreme dengue activity across Brazilian states, particularly in places where observed incidence exceeded historical levels.

Here, we investigate whether temperature-related indicators improve dengue incidence prediction during an extreme epidemic, using the exceptional 2024 outbreak in Brazil as a case study. We first characterize the spatiotemporal occurrence of extreme dengue episodes across Brazilian federative units and then evaluate the predictive contribution of thermal indicators using different machine-learning and statistical approaches. By comparing models with and without thermal information, we assess the potential additional predictive value of temperature-related indicators beyond recent dengue incidence. Our findings highlight both the potential contribution of thermal indicators to dengue prediction and the challenges of anticipating exceptional epidemic peaks.

## 2 Data and Methods

### 2.1 Data sources and predictor construction

Weekly dengue incidence data were obtained from the InfoDengue platform [39]. Municipal notifications were aggregated into the 27 Brazilian federative units, resulting in 782 weekly observations covering the period from January 2010 to December 2024. Dengue incidence rates were calculated per 100,000 inhabitants using the 2022 Brazilian national census population as a fixed denominator throughout the study period [40].

Daily near-surface air temperature data were obtained from the ERA5 reanalysis dataset [41] for the period 1980–2024 and spatially aggregated at the state level using official IBGE boundaries [42]. Daily temperature anomalies were calculated as deviations from the historical climatological mean for the corresponding calendar day, based on the reference period from 1 January 1980 to 2 January 2010. Temperature data and anomalies were subsequently aggregated to epidemiological weeks (for details, see the Supplementary Information).

We also derived two indicators of thermal suitability for dengue transmission based on established temperature ranges [2]: the weekly number of days with daily mean temperatures within the optimal temperature range (26–29 °C; *n*_optimal_) and the weekly number of days with daily mean temperatures within the possible temperature range (18–34 °C; *n*_possible_).

Weekly dengue incidence per 100,000 inhabitants was used as the response variable. All predictors were constructed using observations from the four preceding epidemiological weeks (lags 1–4). Three groups of predictor configurations were evaluated: dengue-only, climate-only, and combined dengue–climate configurations. Climate predictors included mean, minimum, and maximum temperature measurements and anomalies, as well as indicators of thermal suitability. The complete predictor configurations are summarized in Table S1 in the Supplementary Information.

### 2.2 Regression algorithms

Three regression approaches were evaluated: Random Forest (RF), Extreme Gradient Boosting (XGBoost), and a spline-based additive regression model with Ridge regularization (hereafter referred to as GAM). RF and XGBoost are tree-based ensemble methods, whereas the spline-based approach represents nonlinear predictor effects using cubic spline basis functions with Ridge regularization. Models were fitted independently for each Brazilian federative unit using the lagged epidemiological and/or climate predictors defined by each model configuration.

### 2.3 Model training and temporal validation

Models were trained independently for each state using observations from 2010–2023, with 2024 reserved for testing. Predictions for 2024 followed a rolling one-step-ahead strategy. For each predicted week, the models used observed dengue incidence and climate conditions from preceding weeks, rather than previously predicted incidence values. Hyperparameter optimization was performed separately for each algorithm, predictor configuration, and state using time-series cross-validation with four expanding-window splits. Optimal hyperparameters were selected by minimizing the mean root mean squared error (RMSE) across validation folds. Detailed hyperparameter search spaces and optimization procedures are provided in the Supplementary Material. Following optimization, each model was refitted using the full training period (2010–2023).

## 3 Results

### 3.1 Spatial distribution of dengue incidence and extreme dengue episodes

Figure 1(a) shows the cumulative sum of weekly dengue incidence rates across Brazilian states from 2010 to 2023, expressed per 100,000 inhabitants. Darker shades indicate higher cumulative incidence over the reference period. The spatial distribution reveals substantial heterogeneity across Brazil, with relatively high cumulative incidence in several states in the Central-West and Northeast regions. In contrast, some southern states, such as Rio Grande do Sul (RS) and Santa Catarina (SC), exhibited comparatively lower cumulative incidence during this period.

**Figure 1:**
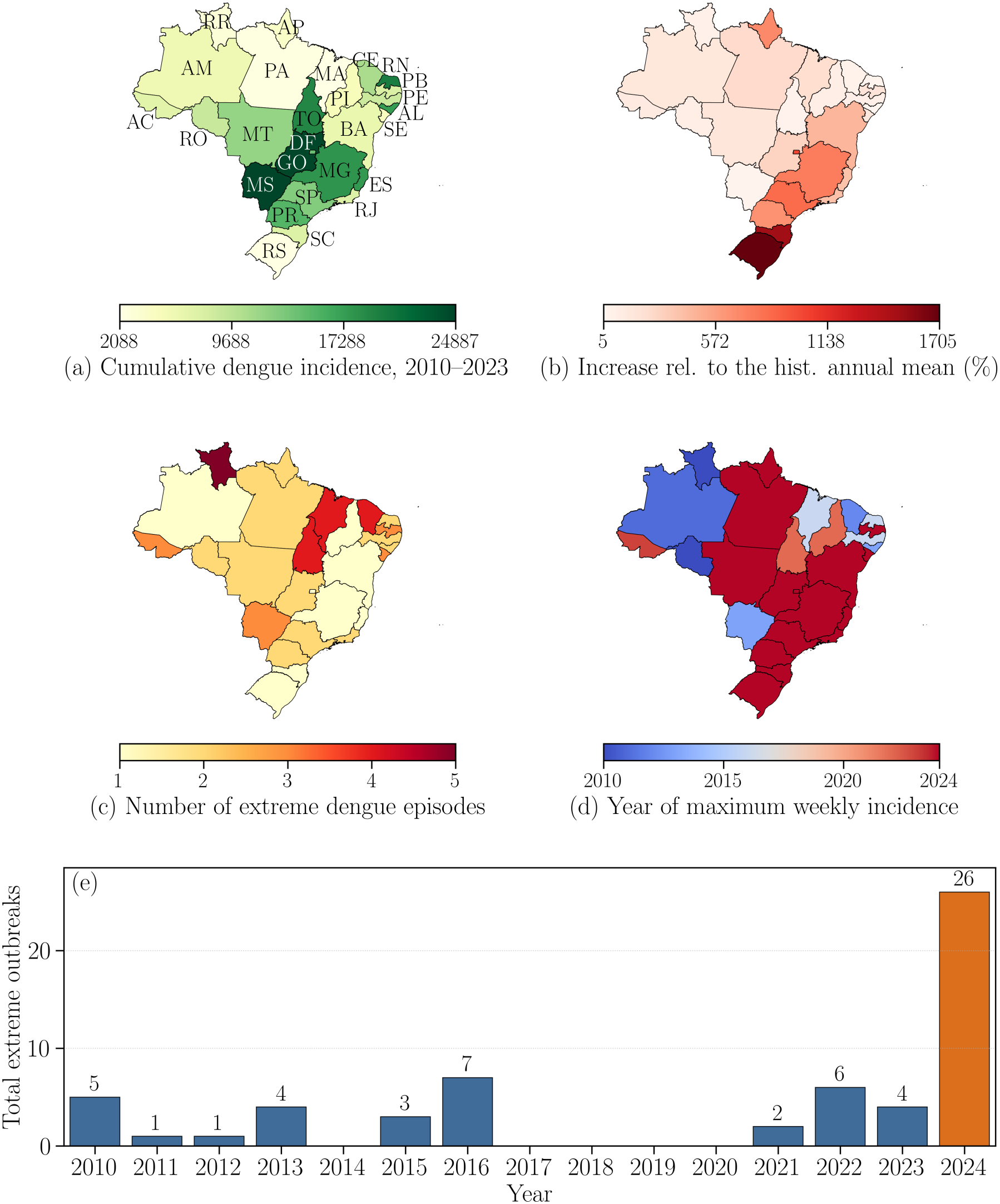
Spatial and temporal distribution of dengue incidence and extreme dengue episodes across Brazilian federative units. (a) Cumulative dengue incidence from 2010 to 2023, expressed as the sum of weekly incidence rates per 100,000 inhabitants. (b) Percentage increase in dengue incidence in 2024 relative to the mean annual incidence over 2010–2023. Darker shades indicate higher values in both panels. (c) Number of extreme dengue episodes identified in each state using the state-specific 99th percentile (P99) threshold of weekly dengue incidence rates. (d) Year in which the maximum weekly incidence occurred in each state during 2010–2024. (e) Annual number of extreme dengue episodes across all states, assigned to the year in which each episode reached its peak incidence. An extreme episode was defined as one or more consecutive weeks with incidence rates exceeding the state-specific P99 threshold. Thresholds were calculated separately for each state using the entire 2010–2024 study period.

To assess the magnitude of the 2024 outbreak relative to the historical baseline, Fig. 1(b) shows the percentage increase in the sum of weekly dengue incidence rates in 2024 compared with the mean annual value calculated over 2010–2023. This comparison reveals marked differences across states, with some experiencing increases exceeding 1,000% relative to their historical annual means. These results highlight the exceptional magnitude of the 2024 outbreak in several Brazilian federative units and its heterogeneous spatial distribution.

To identify periods of exceptionally high dengue incidence, we used a state-specific percentile-based threshold. For each Brazilian state, we calculated the 99th percentile (P99) of the distribution of weekly dengue incidence rates during 2010–2024. A week was classified as extreme when its incidence rate exceeded the corresponding threshold [43, 44]. Because the thresholds were calculated using the complete study period, including 2024, they provide a retrospective characterization of extreme dengue activity. The corresponding time series and thresholds are presented in Fig. S1 (Supplementary Material).

To identify distinct extreme dengue episodes, consecutive weeks exceeding the state-specific threshold were grouped into a single episode. This approach accounts for spatial heterogeneity in dengue incidence across Brazil. The number of extreme episodes identified in each federative unit is shown in Fig. 1(c). One state in the North recorded five extreme episodes, while three states in the Northeast recorded three episodes each. Most other states recorded three or fewer episodes during the study period. To further characterize the spatial distribution of exceptional dengue activity, we identified the year in which each state recorded its highest weekly incidence (Fig. 1(d)). Notably, 14 of the 27 federative units reached their maximum weekly incidence in 2024.

Complementing these findings, we quantified the annual number of extreme dengue episodes across Brazilian federative units (Fig. 1(e)). Each episode was assigned to the year in which its peak incidence occurred. Between 2010 and 2023, the highest number of episodes was recorded in 2016, with seven episodes, followed by 2022, with six. No episodes were identified from 2017 to 2020, while relatively few occurred in the other years. In contrast, 2024 showed a marked increase, with 26 episodes, substantially exceeding the counts observed in all previous years. This result highlights the exceptional magnitude of the 2024 epidemic in terms of the frequency of state-level episodes exceeding the threshold.

Eleven states recorded extreme dengue episodes exclusively in 2024: Pará (PA), Rondônia (RO), Bahia (BA), the Federal District (DF), Goiás (GO), Minas Gerais (MG), Espírito Santo (ES), São Paulo (SP), Paraná (PR), Santa Catarina (SC), and Rio Grande do Sul (RS). In contrast, six states did not record any extreme episodes in 2024: Amazonas (AM), Rio Grande do Norte (RN), Piauí (PI), Pernambuco (PE), Tocantins (TO), and Mato Grosso do Sul (MS).

### 3.2 Climate conditions associated with extreme dengue events

To investigate the thermal conditions associated with extreme dengue events, we compared weekly temperature indicators between extreme and non-extreme weeks across the 27 Brazilian federative units. Overall, 215 extreme weeks were identified, compared with 20,899 non-extreme weeks in the dataset.

The pooled comparison revealed consistently higher temperatures during extreme weeks. Mean temperature was approximately 0.88 *^◦^*C higher during extreme weeks than during non-extreme weeks, while the differences in maximum and minimum temperatures were approximately 0.27 *^◦^*C and 1.55 *^◦^*C, respectively. The larger difference in minimum temperature suggests that extreme dengue weeks were particularly associated with warmer nighttime or lower-temperature conditions. Furthermore, all three temperature anomaly indicators showed higher mean values during extreme weeks. Mean, minimum, and maximum temperature anomalies were approximately 1.08 *^◦^*C, 0.97 *^◦^*C, and 1.14 *^◦^*C, respectively, compared with 0.52 *^◦^*C, 0.35 *^◦^*C, and 0.65 *^◦^*C during non-extreme weeks. These differences indicate that extreme weeks generally occurred under warmer-than-usual conditions relative to the historical climatology of each state.

Indicators based on temperature ranges also showed differences between the two groups. Extreme weeks had, on average, 2.80 days within the optimal temperature range for dengue transmission (26–29 *^◦^*C), compared with 2.17 days during non-extreme weeks. In contrast, the number of days within the broader possible transmission range (18–34 *^◦^*C) differed only slightly between the groups (6.93 and 6.64 days, respectively). This limited difference is consistent with the high frequency of days already falling within the possible range across much of Brazil, suggesting that the optimal-range indicator may provide greater discrimination between extreme and non-extreme weeks.

The state-level analysis further revealed that these patterns were not spatially uniform, although positive differences predominated for most temperature indicators. Minimum temperature was higher during extreme weeks in 24 of the 27 states, while mean temperature was higher in 18 states. Positive differences were also observed for mean, minimum, and maximum temperature anomalies in 21, 21, and 19 states, respectively. The number of days within the optimal temperature range was higher during extreme weeks in 17 states, whereas the number of days within the possible range showed limited discriminatory capacity. These results indicate that the association between extreme dengue weeks and warmer thermal conditions was geographically widespread, but its magnitude and consistency varied among states.

Because temperature and dengue incidence both exhibit seasonal patterns, we further compared extreme and non-extreme weeks within the same calendar month for each state. This approach reduced the influence of differences in the seasonal distribution of observations. The results remained consistent with the initial comparison: mean temperature anomalies were higher during extreme weeks in 66 of the 82 available state-month comparisons (80.5%), while minimum temperature anomalies were higher in 65 comparisons (79.3%). Maximum temperature anomalies showed positive differences in 57 comparisons (69.5%). The mean differences across these comparisons were approximately 0.78 *^◦^*C, 0.76 *^◦^*C, and 0.80 *^◦^*C for mean, minimum, and maximum temperature anomalies, respectively. Thus, the predominance of positive temperature anomalies during extreme weeks persisted when comparisons were restricted to similar periods of the year.

The state-level distribution of these month-adjusted differences also highlights geographical heterogeneity (Fig. 2). Positive differences in mean, minimum, and maximum temperature anomalies predominated across the country, although their magnitudes varied considerably among states. The largest positive differences were generally observed in southern Brazil, particularly in Paraná, Santa Catarina, and Rio Grande do Sul, indicating that extreme dengue weeks in these states were associated with substantially warmer-than-usual conditions relative to the same calendar months. In contrast, Amazonas exhibited negative differences across the temperature anomaly indicators. The number of days within the optimal temperature range also displayed considerable spatial variability, with the largest positive differences observed in Mato Grosso, Amapá, Maranhão, and Pará, whereas Amazonas showed a pronounced negative difference. These contrasting spatial patterns suggest that temperature anomalies and the frequency of days within transmission-optimal temperature ranges capture complementary aspects of the thermal conditions associated with extreme dengue weeks.

**Figure 2:**
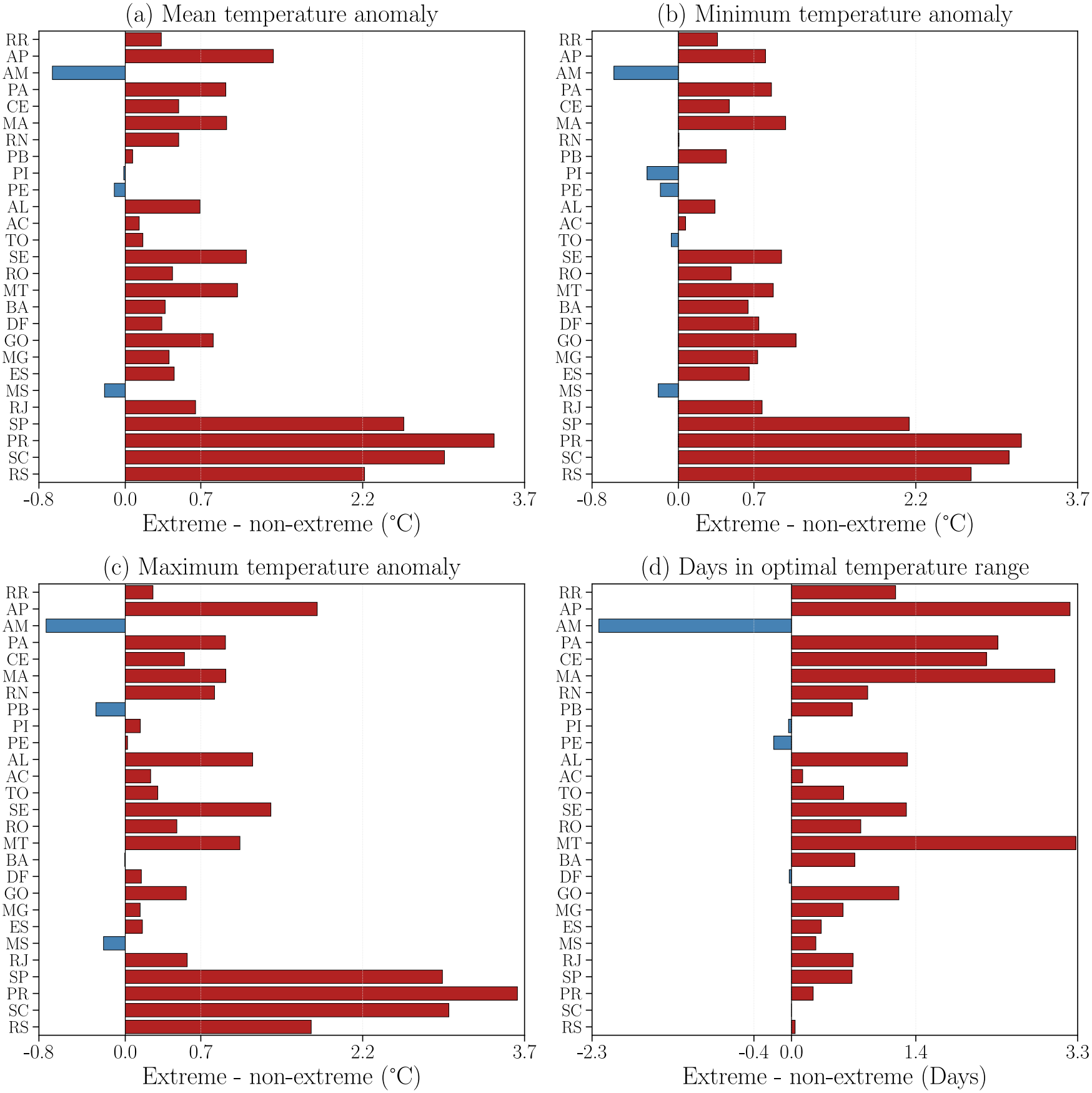
Differences in thermal indicators between extreme and non-extreme dengue weeks across Brazilian federative units. Differences were calculated within the same calendar month and subsequently averaged across months for each state. (a) Mean temperature anomaly, (b) minimum temperature anomaly, (c) maximum temperature anomaly, and (d) number of days per epidemiological week within the optimal temperature range for dengue transmission (26–29 *^◦^*C). Positive (red) and negative (blue) values indicate higher and lower values, respectively, during extreme weeks. States are ordered approximately from north to south.

Taken together, these findings suggest that extreme dengue weeks in Brazil were generally associated with warmer-than-usual conditions, particularly higher minimum temperatures and positive temperature anomalies. The persistence of this pattern in comparisons within the same calendar month strengthens the evidence that the observed differences are not explained solely by the seasonal distribution of dengue cases. Moreover, the greater number of days within the optimal temperature range during extreme weeks suggests that this indicator may complement conventional temperature measurements when characterizing thermal conditions associated with dengue extremes. A summary of the key findings is present in Table S2.

To further quantify the association between thermal conditions and the occurrence of extreme dengue weeks, we fitted generalized linear models (GLMs) with a binomial error distribution and a logit link function. The binary response variable indicated whether a given epidemiological week was classified as extreme (1) or non-extreme (0). Four separate logistic regression models were fitted, each considering a different thermal indicator. Further methodological details are provided in the Supplementary Information. All four thermal indicators showed positive and statistically significant associations with the occurrence of extreme dengue weeks (Table 1). These results indicate that a 1 *^◦^*C increase in mean temperature anomaly was associated with approximately 44.5% higher odds of an extreme week. The strongest association was observed for minimum temperature anomalies, corresponding to approximately 83.6% higher odds per 1 *^◦^*C increase. Maximum temperature anomalies also showed a positive association, equivalent to approximately 21.9% higher odds per 1 *^◦^*C increase. Finally, each additional day within the optimal temperature range was associated with approximately 12.2% higher odds of an extreme week.

**Table 1:**
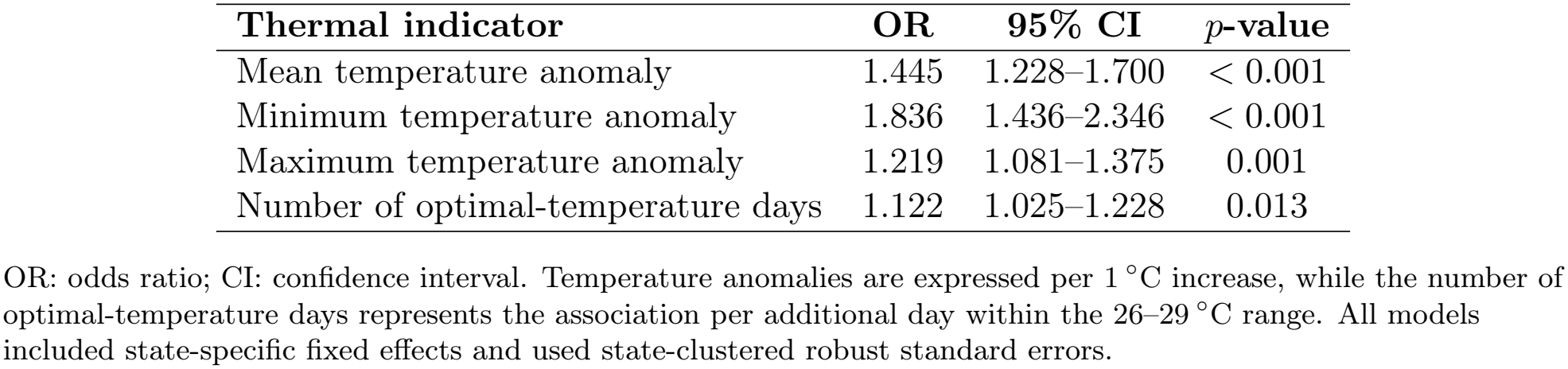
Associations between thermal indicators and the occurrence of extreme dengue weeks estimated using logistic regression models.

The comparatively stronger association observed for minimum temperature anomalies is noteworthy. It suggests that unusually warm conditions during the cooler part of the daily temperature cycle may be particularly relevant to the occurrence of extreme dengue weeks. One possible interpretation is that elevated minimum temperatures reduce the duration or frequency of cooler conditions, potentially allowing more persistent thermal conditions favorable to mosquito development, survival, and viral transmission. This interpretation is biologically plausible, but the present observational analysis does not establish the underlying mechanism or demonstrate a causal effect. Furthermore, the stronger association for minimum temperature anomalies should not be interpreted as evidence that minimum temperature is independently more influential than the other temperature indicators, since the models were fitted separately and did not estimate their mutually adjusted effects.

The positive association between the number of days within the optimal temperature range provides a complementary perspective. Unlike temperature anomalies, which quantify departures from the local historical climatology, this indicator describes how often weekly conditions fall within a temperature range considered favorable for dengue transmission. Its association with extreme weeks suggests that the occurrence of transmission-favorable temperatures may also be relevant when characterizing extreme dengue activity. However, the number of days within this range is a simplified representation of thermal suitability and does not capture other environmental, entomological, or epidemiological determinants of transmission.

### 3.3 Comparative performance of machine-learning models

We evaluated the predictive performance of three machine-learning approaches – Random Forest (RF), XGBoost (XGB), and spline-based additive regression (GAM) — across the 27 Brazilian federative units during the 2024 dengue epidemic. Overall, the results revealed substantial spatial variability in predictive performance, as well as differences in the contribution of climate-related predictors between algorithms and states.

Across the three approaches, models that combined lagged dengue incidence with climate-related predictors generally achieved lower prediction errors than their dengue-only counterparts. The best-performing combined configuration was selected in 18 states for RF, 20 for XGBoost, and 21 for GAM, corresponding to 66.7%, 74.1%, and 77.8% of the federative units, respectively. These comparisons are exploratory, as the best-performing configurations were identified based on their performance during the 2024 evaluation period. Nevertheless, the results suggest that climate-related information may complement recent dengue incidence, although the estimated improvements require independent validation. The magnitude of these improvements varied considerably among states, and dengue-only models remained the best-performing configuration in several federative units, indicating that the potential predictive contribution of climate-related variables depended on both the modeling approach and the regional context. Detailed state-level performance metrics and selected predictor configurations are provided in Tables S3–S5.

The temporal predictions from the RF models (Fig. 3) showed that the algorithm was generally able to reproduce the broad temporal evolution of dengue incidence in several federative units. This was particularly evident in Amazonas, Ceará, Maranhão, Rio Grande do Norte, Mato Grosso do Sul, and Rondônia, where the predicted series followed the main epidemic waves and subsequent declines. In these states, the predictions captured important aspects of the observed temporal dynamics, indicating that the models were able to represent the progression of dengue incidence throughout much of 2024.

**Figure 3:**
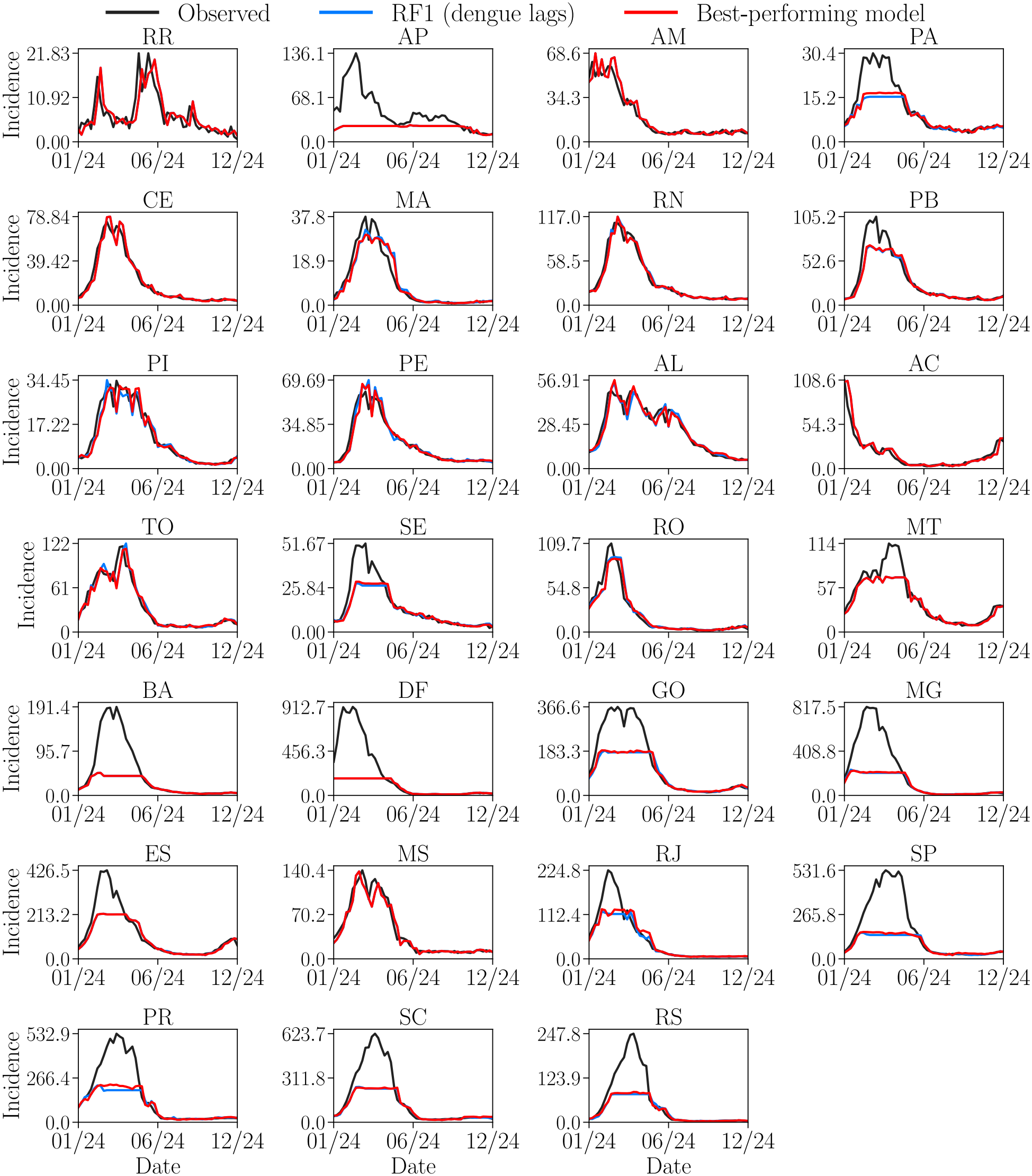
Observed and predicted weekly dengue incidence per 100,000 inhabitants across the 27 Brazilian federative units in 2024. Black lines represent observed incidence, blue lines represent predictions from the dengue-only Random Forest model (RF1), and red lines represent predictions from the best-performing model for each state. When the dengue-only model yields the lowest RMSE, the blue and red curves coincide. Detailed performance metrics are reported in Table S3.

Nevertheless, RF predictions showed considerable limitations in capturing the magnitude of the most pronounced epidemic peaks. This was particularly evident in Bahia, Minas Gerais, São Paulo, Paraná, Santa Catarina, and Rio Grande do Sul, where predicted incidence substantially underestimated the observed values. Paraná, Santa Catarina, and Rio Grande do Sul have historically experienced comparatively lower dengue incidence, and the exceptional intensity of the 2024 epidemic in these states may therefore have posed an additional challenge for models trained on historical observations. Similar discrepancies were also apparent in Amapá and the Federal District, where model performance was comparatively lower.

These results suggest that although RF reproduced the general temporal patterns in several states, its predictive capacity was more limited during periods of exceptionally high dengue incidence, in particular in states that did not report previous extreme outbreaks. Furthermore, the inclusion of climate-related predictors did not consistently overcome this limitation, indicating that thermal information alone was insufficient to reproduce the full magnitude of the most extreme epidemic peaks when previous extreme outbreaks were not present.

The XGBoost models also reproduced the general temporal evolution of dengue incidence in several states (Fig. 4). Their predictions followed the main epidemic waves and subsequent declines, with particularly good agreement in states where the models achieved higher coefficients of determination, including Ceará, Maranhão, Rio Grande do Norte, Alagoas, and Mato Grosso do Sul. The results were broadly consistent with those obtained using RF, suggesting that both tree-based approaches were able to capture important features of the temporal dynamics of dengue incidence during 2024. Despite this overall agreement, XGBoost also underestimated the magnitude of several pronounced epidemic peaks. This limitation was especially evident in Bahia, the Federal District, Goiás, Minas Gerais, Paraná, São Paulo, Santa Catarina, and Rio Grande do Sul; which register extreme outbreaks only in 2024. The discrepancies indicate that improvements in overall prediction error did not necessarily translate into a more accurate representation of the most intense epidemic episodes. Nevertheless, XGBoost showed the highest frequency of improvement over its dengue-only counterpart among the two tree-based approaches, with combined configurations selected in 20 states. The substantial reductions in RMSE observed in some states, particularly Amazonas, Maranhão, and Rio Grande do Sul, further indicate that the contribution of climate-related predictors could be considerable in specific regional contexts, even though this improvement was not uniform across Brazil.

**Figure 4:**
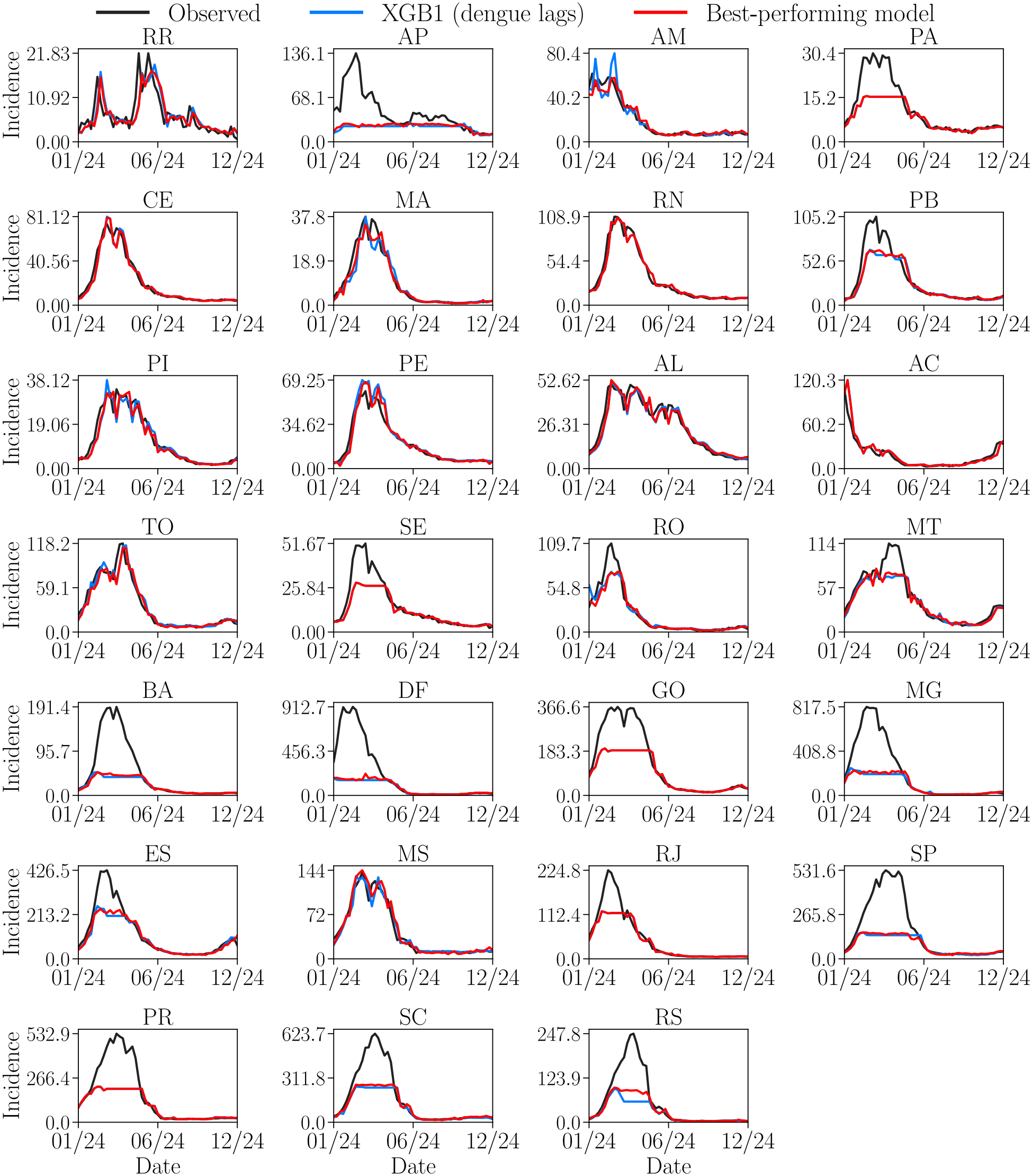
Observed and predicted weekly dengue incidence per 100,000 inhabitants across the 27 Brazilian federative units in 2024. Black lines represent observed incidence, blue lines represent predictions from the dengue-only XGBoost model (XGB1), and red lines represent predictions from the best-performing model for each state. When the dengue-only model achieves the lowest RMSE, the blue and red curves coincide. Detailed performance metrics are provided in Table S4.

The spline-based additive regression models showed a similar capacity to reproduce the broad temporal dynamics of dengue incidence (Fig. 5). The predicted series followed the main epidemic waves and subsequent declines in several states, particularly Amazonas, Ceará, Maranhão, Paraíba, Pernambuco, Rio Grande do Norte, and Rondônia. In some cases, the predictions from the dengue-only and combined configurations were closely aligned, suggesting that recent dengue incidence already captured a substantial part of the temporal variation represented by the models. This pattern is consistent with the relatively small differences in RMSE between these configurations in several federative units.

**Figure 5:**
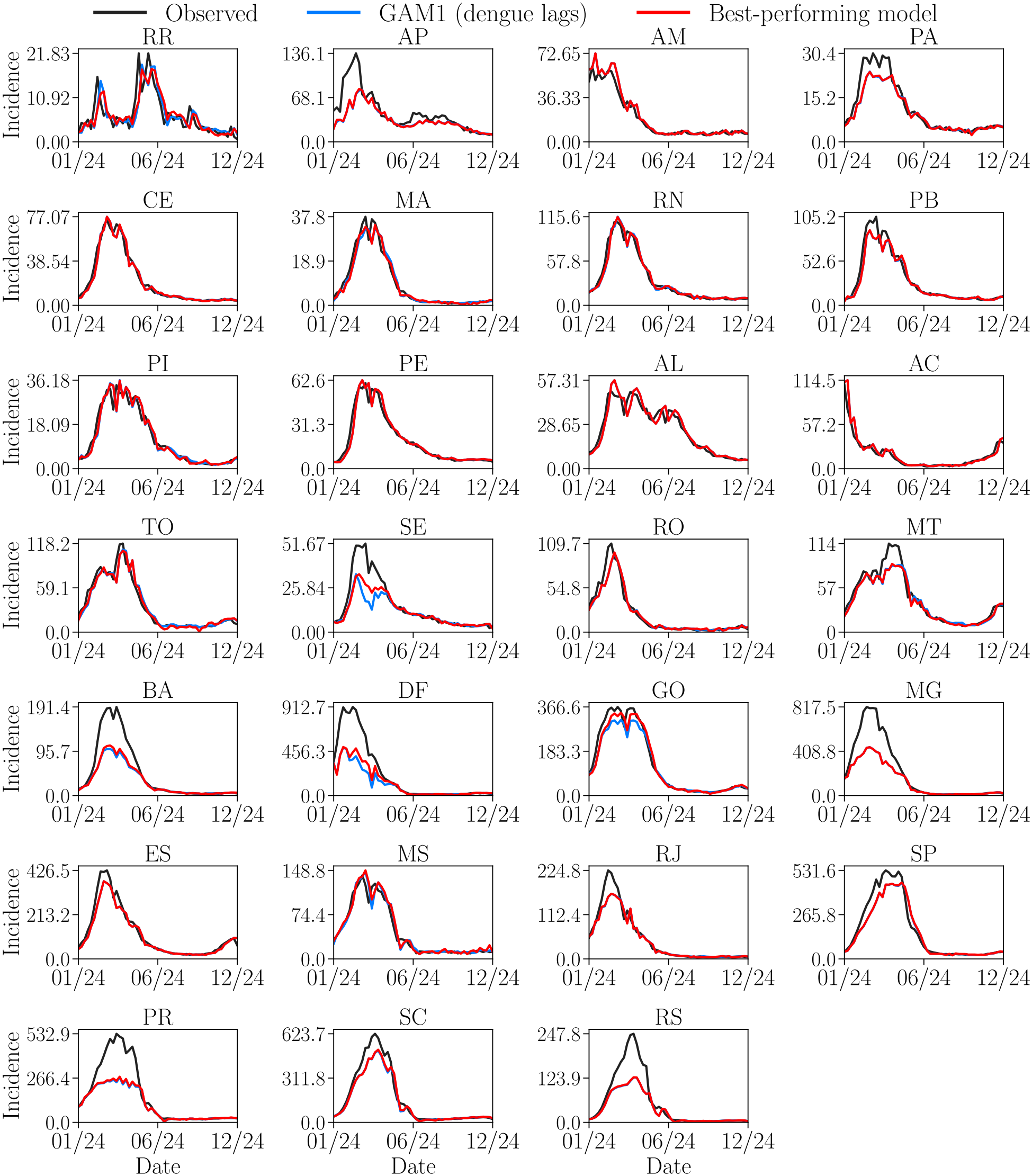
Observed and predicted weekly dengue incidence per 100,000 inhabitants across the 27 Brazilian federative units during 2024. Black lines represent observed incidence, blue lines represent predictions from the dengue-only spline-based additive regression model (GAM1), and red lines represent predictions from the best-performing model for each state. When the dengue-only model achieves the lowest RMSE, the blue and red curves coincide. Detailed performance metrics are shown in Table S5.

As observed for RF and XGBoost, GAM predictions also showed difficulty in reproducing the magnitude of the most pronounced incidence peaks. Substantial underestimation was particularly evident in Bahia, Minas Gerais, Paraná, and Rio Grande do Sul, with similar discrepancies in the Federal District and São Paulo. Thus, although the spline-based transformations allowed flexible relationships between predictors and dengue incidence to be represented, this flexibility did not consistently translate into a more accurate reproduction of the exceptionally high incidence levels observed during 2024. Notably, GAM presented the highest frequency of improvement when climate-related predictors were incorporated, with combined configurations selected in 21 states. However, this greater frequency of improvement did not eliminate the common limitation in capturing the most intense epidemic peaks.

A comparison across the three algorithms reveals both common patterns and differences in their predictive performance. First, all approaches showed substantial spatial heterogeneity, with states in which predictions closely followed the observed temporal dynamics and others in which model performance was considerably lower. Second, the three algorithms frequently benefited from the inclusion of climate-related predictors, although the frequency of improvement was somewhat higher for GAM and XGBoost than for RF. These findings suggest that the additional information provided by climate variables was relevant across different modeling approaches, rather than being restricted to a specific algorithm. However, the variability in the selected predictor configurations and in the magnitude of performance improvements indicates that the relationship between climate information and dengue incidence was not consistent across federative units.

More importantly, the three approaches shared a common limitation: they were generally more successful at reproducing the broad temporal evolution of dengue incidence than at capturing the magnitude of the most pronounced epidemic peaks. This limitation was particularly evident in several states that experienced intense outbreaks in 2024, including Bahia, Minas Gerais, Paraná, Santa Catarina and Rio Grande do Sul. The consistency of this pattern across different algorithms suggests that the difficulty in predicting exceptional epidemic intensification was not specific to any particular modeling technique. Rather, it may reflect limitations in the information contained in the predictors considered here and in the ability of models trained on historical observations to represent epidemic dynamics that reach exceptionally high levels. Notably, the spline-based additive regression approach generally reproduced the magnitude of several pronounced epidemic peaks more closely than the tree-based models, particularly in states that experienced exceptional incidence levels in 2024. Nevertheless, substantial underestimation remained in several states, indicating that increased flexibility did not fully overcome the difficulty of predicting epidemic intensification beyond historical levels.

Together, these results highlight an important distinction between improving the prediction of weekly dengue incidence and accurately anticipating the magnitude of an extreme epidemic event. Although climate-related predictors frequently improved model performance relative to dengue-only configurations, these improvements did not consistently translate into a better representation of the exceptional peaks observed in 2024. Therefore, incorporating climate information may improve dengue incidence predictions in some Brazilian states, but additional information or modeling strategies may be required to better capture episodes of extreme epidemic intensification.

## 4 Discussion

The 2024 dengue outbreak in Brazil represented an exceptional epidemiological event, both in terms of its magnitude and spatial distribution. Our analysis identified 26 extreme dengue episodes across Brazilian federative units in 2024, substantially exceeding the annual numbers observed during 2010–2023, when the highest counts were seven episodes in 2016 and six in 2022. Furthermore, 14 of the 27 federative units recorded their highest weekly dengue incidence during 2024, highlighting the exceptional nature of this outbreak at the national scale. Nevertheless, the spatial distribution of extreme events was heterogeneous: 11 states experienced extreme outbreaks exclusively in 2024, whereas six states did not exceed their respective extreme-event thresholds during that year. These findings demonstrate that, although 2024 was exceptional at the national level, the intensity and occurrence of extreme dengue activity varied considerably across Brazil. This spatial heterogeneity emphasizes the importance of considering regional characteristics when identifying and characterizing extreme dengue events.

An important finding of this study is the association between extreme dengue weeks and warmer thermal conditions. Across the country, extreme weeks were generally characterized by higher temperatures and more positive temperature anomalies than non-extreme weeks. This pattern was particularly evident for minimum temperature anomalies, which showed the strongest estimated association with extreme dengue occurrence among the thermal indicators examined in separate logistic regression models. A 1 *^◦^*C increase in minimum temperature anomaly was associated with approximately 84% higher odds of an extreme dengue week. The corresponding associations for mean and maximum temperature anomalies were weaker, although also positive and statistically significant. This result suggests that unusually warm conditions during the cooler part of the daily temperature cycle may be particularly relevant to the thermal conditions associated with extreme dengue activity. Higher minimum temperatures may reduce the frequency or duration of cooler conditions, potentially creating more favorable conditions for mosquito development, survival, and viral transmission. However, this interpretation remains hypothetical, as our observational analysis does not establish the underlying biological mechanisms or demonstrate a causal relationship.

Despite the predominance of positive temperature anomalies at the national level, the spatial analysis revealed substantial geographical heterogeneity. The largest positive differences in temperature anomalies were generally observed in southern Brazil, particularly in Paraná, Santa Catarina, and Rio Grande do Sul. This pattern is noteworthy because these states experienced substantial dengue outbreaks in 2024, despite historically presenting lower cumulative incidence than several states in the North, Northeast, and Central-West regions. The occurrence of extreme outbreaks in these locations, together with the observed positive temperature anomalies, suggests that unusually warm conditions may have contributed to more favorable thermal environments for dengue transmission. Conversely, Amazonas exhibited negative differences across the temperature anomaly indicators, illustrating that the association between thermal conditions and extreme dengue activity was not spatially uniform. These contrasting patterns indicate that temperature anomalies may help characterize regional differences in the thermal conditions associated with dengue extremes, but should not be interpreted as a sufficient explanation for their occurrence.

The within-month comparisons further support the association between warmer-than-usual conditions and extreme dengue activity. Positive differences in temperature anomalies predominated when extreme and non-extreme weeks were compared within the same calendar month and state. This consistency suggests that the observed thermal differences were not explained solely by the seasonal distribution of dengue cases. In addition, the higher number of days within the optimal temperature range during extreme weeks indicates that temperature anomalies and transmission-related thermal thresholds capture complementary aspects of the thermal environment. While anomalies describe departures from local historical conditions, the number of days within the optimal range reflects the frequency of temperatures considered favorable for dengue transmission. Together, these indicators provide complementary information for characterizing the thermal conditions associated with extreme dengue weeks.

An additional objective of this study was to investigate whether climate-related information could improve predictions of dengue incidence during 2024. Across the three evaluated algorithms, combining climate predictors with recent dengue incidence resulted in lower prediction errors in most Brazilian states. The best-performing combined configuration was identified in 18 states for Random Forest, 20 for XGBoost, and 21 for spline-based additive regression. Although these comparisons are exploratory, they suggest that climate-related information may provide complementary predictive value beyond recent dengue incidence, with the magnitude of the potential improvement varying considerably across states. In contrast, climate-only configurations did not outperform models based exclusively on previous dengue incidence. This finding emphasizes the importance of recent epidemiological information for predicting dengue dynamics, while suggesting that climate variables may provide additional information. Furthermore, no single climate predictor configuration consistently outperformed the others across all federative units, reinforcing the spatial heterogeneity of dengue dynamics in Brazil.

Despite the improvements in predictive performance, all three modeling approaches shared an important limitation: they were generally more successful in reproducing the broad temporal evolution of dengue incidence than in capturing the magnitude of the most pronounced epidemic peaks. Although several models reproduced the main epidemic waves and subsequent declines during 2024, predicted incidence frequently underestimated the observed values during the most intense outbreaks. This limitation was particularly evident in several states that experienced pronounced epidemic peaks, including Bahia, Minas Gerais, Paraná, and Rio Grande do Sul. The consistency of this pattern across Random Forest, XGBoost, and spline-based additive regression suggests that the difficulty in representing exceptional epidemic intensification was not restricted to a particular modeling algorithm. Rather, it may reflect limitations in the information provided by the selected predictors and in the ability of models trained on historical observations to represent epidemic dynamics that reach exceptionally high levels.

One possible explanation is that extreme epidemic intensification results from the interaction of multiple factors that are not fully represented in our predictor set. In addition to temperature, dengue transmission is influenced by precipitation, humidity, vector abundance, circulating viral serotypes, population immunity, human mobility, urbanization, and vector-control interventions. Changes in these factors may contribute to epidemic amplification beyond what can be explained by recent incidence and thermal conditions alone. The difficulty in reproducing the largest epidemic peaks may also reflect the limited range of epidemiological conditions represented in the training data. Since the models were trained using observations from 2010 to 2023, they may have had limited capacity to represent incidence levels substantially exceeding those observed in previous years. This limitation is particularly relevant when the objective is to predict extreme events rather than to reproduce average temporal dynamics. Consequently, improvements in overall prediction error do not necessarily imply an equivalent improvement in the prediction of exceptional epidemic peaks.

Several methodological limitations should be considered when interpreting these findings. First, the extreme-event thresholds were calculated using the complete 2010–2024 period, including the year evaluated as exceptional. These thresholds therefore provide a retrospective characterization of extreme dengue activity rather than prospective warning criteria. Second, although model hyperparameters were optimized using data from 2010–2023, the best-performing predictor configurations were identified based on their performance during the 2024 evaluation period. This procedure may introduce optimistic bias into the estimated improvements associated with climate-related predictors, which should therefore be interpreted as exploratory. Finally, predictions were generated using a rolling one-week-ahead strategy based on recent observed incidence, rather than forecasting the entire 2024 epidemic in advance. These considerations should be taken into account when assessing the implications of our findings for operational dengue forecasting.

## 5 Conclusions

Our findings demonstrate that the 2024 dengue outbreak was exceptional not only in its national magnitude but also in its heterogeneous spatial expression. The results further highlight the relevance of warmer-than-usual thermal conditions, particularly minimum temperature anomalies, in characterizing weeks of extreme dengue activity. Although climate-related predictors were associated with reductions in overall prediction error in several states, the three algorithms consistently struggled to reproduce the magnitude of the most pronounced epidemic peaks. These findings underscore the distinction between predicting general dengue dynamics and anticipating exceptional epidemic intensification. The integration of additional environmental, entomological, virological, and epidemiological indicators, together with spatially explicit modeling approaches and validation strategies focused on extreme events, represents an important direction for improving dengue early-warning systems and identifying future extreme outbreaks.

## Declarations

### Ethics approval and consent to participate

Not applicable. This study analyzed publicly available, aggregated epidemiological and climate data and did not involve individual-level participant data.

## Consent for publication

Not applicable.

## Availability of data and materials

The epidemiological data analyzed in this study were obtained from InfoDengue, and the meteorological data were obtained from ERA5. The processed datasets and computational codes supporting the analyses are available in the Zenodo repository at https://doi.org/10.5281/zenodo.24159399.

## Competing interests

The authors declare that they have no competing interests.

## Funding

This work was supported in part by FAPESP under grants Nos. 2024/05700-5, 2025/02318-5, and 2025/24097-0; by the Spanish Ministerio de Ciencia e Innovación (MICINN) through the Ramón y Cajal grant RYC2021-031380-I; by the Basque Government through the BERC 2022–2025 programme; and by the Spanish Ministry of Science, Innovation and Universities through the BCAM Severo Ochoa accreditation CEX2021-001142-S (MICINN/AEI/10.13039/501100011033).

## Authors’ contributions

E.C.G.: Conceptualization, Methodology, Software, Validation, Formal analysis, Investigation, Writing – Original Draft, Writing – Review & Editing, Funding acquisition; M.A.: Conceptualization, Methodology, Software, Validation, Formal analysis, Investigation, Writing – Original Draft, Writing – Review & Editing, Funding acquisition. All authors reviewed the manuscript.

## Acknowledgements

E.C.G. acknowledges financial support from FAPESP under grants Nos. 2024/05700-5, 2025/02318-5, and 2025/24097-0. M.A. acknowledges financial support from the Spanish Ministerio de Ciencia e Innovación (MICINN) through the Ramón y Cajal grant RYC2021-031380-I. This research was supported by the Basque Government through the BERC 2022–2025 programme and by the Spanish Ministry of Science, Innovation and Universities through the BCAM Severo Ochoa accreditation CEX2021-001142-S (MICINN/AEI/10.13039/501100011033). The authors used ChatGPT (OpenAI) to assist with English-language editing. All changes incorporated into the manuscript were reviewed and approved by the authors, who take full responsibility for the scientific content.

## Notes

### Competing Interest Statement

The authors have declared no competing interest.

## References

[1] W. H. Organization, Dengue: https://www.who.int/news-room/fact-sheets/detail/dengue-and-severe-dengue, WHO (2025).

[2] E. A. Mordecai, J. M. Cohen, M. V. Evans, P. Gudapati, L. R. Johnson, C. A. Lippi, K. Miazgowicz, C. C. Murdock, J. R. Rohr, S. J. Ryan, V. Savage, M. S. Shocket, A. Stewart Ibarra, M. B. Thomas, D. P. Weikel, Detecting the impact of temperature on transmission of zika, dengue, and chikungunya using mechanistic models, PLOS Neglected Tropical Diseases 11 (2017) e0006935.

[3] S. Naish, P. Dale, J. S. Mackenzie, J. McBride, K. Mengersen, S. Tong, Climate change and dengue: a critical and systematic review of quantitative modelling approaches, BMC Infectious Diseases 14 (167) (2014). doi:10.1186/1471-2334-14-167. URL 10.1186/1471-2334-14-167

[4] C. J. E. Metcalf, K. S. Walter, A. Wesolowski, C. O. Buckee, E. Shevliakova, A. J. Tatem, W. R. Boos, D. M. Weinberger, V. E. Pitzer, Identifying climate drivers of infectious disease dynamics: recent advances and challenges ahead, Proceedings of the Royal Society B: Biological Sciences 284 (1860) (2017) 20170901. arXiv:https://royalsocietypublishing.org/rspb/article-pdf/doi/10.1098/rspb.2017.0901/862628/rspb.2017.0901.pdf, doi: 10.1098/rspb.2017.0901. URL 10.1098/rspb.2017.0901

[5] S. Metelmann, C. Caminade, A. E. Jones, J. M. Medlock, M. Baylis, A. P. Morse, The uk’s suitability for aedes albopictus in current and future climates, Journal of The Royal Society Interface 16 (152) (2019) 20180761. arXiv:https://royalsocietypublishing.org/rsif/article-pdf/doi/10.1098/rsif.2018.0761/890273/rsif.2018.0761.pdf, doi: 10.1098/rsif.2018.0761. URL 10.1098/rsif.2018.0761

[6] A. Mandal, P. Debnath, P. Das, D. Ghosh, A climate-driven mechanistic model of dengue transmission: Linking entomological processes to epidemiological dynamics, Chaos, Solitons and Fractals 204 (2026) 117818. 10.1016/j.chaos.2025.117818. URL https://www.sciencedirect.com/science/article/pii/S0960077925018326

[7] C. S. Rauh, E. C. Araujo, F. Ganem, R. M. Lana, A. S. Leandro, C. A. Martins, F. C. Coelho, C. T. Codeço, L. S. Bastos, S. T. R. Pinho, Assessing mosquito dynamics and dengue transmission in foz do iguaçu, brazil through an enhanced temperature-dependent mathematical model, PLOS ONE 20 (9) (2025) 1–22. doi:10.1371/journal.pone.0330902. URL 10.1371/journal.pone.0330902

[8] M. L. Childs, K. Lyberger, M. J. Harris, M. Burke, E. A. Mordecai, Climate warming is expanding dengue burden in the americas and asia, Proceedings of the National Academy of Sciences 122 (37) (2025) e2512350122.

[9] N. A. M. H. Abdullah, N. C. Dom, S. A. Salleh, H. Salim, N. Precha, The association between dengue case and climate: A systematic review and meta-analysis, One Health 15 (2022) 100452.

[10] R. Lowe, A. Gasparrini, C. J. Van Meerbeeck, C. A. Lippi, R. Mahon, A. R. Trotman, L. Rollock, A. Q. J. Hinds, S. J. Ryan, A. M. Stewart-Ibarra, Nonlinear and delayed impacts of climate on dengue risk in barbados: A modelling study, PLOS Medicine 15 (2018) 1–24.

[11] C. Xu, J. Xu, L. Wang, Long-term effects of climate factors on dengue fever over a 40-year period, BMC Public Health 24 (2024) 1451.

[12] E. C. Gabrick, A. M. Batista, I. L. Caldas, J. Kurths, M. Aguiar, Climate and dengue synchronization in southern brazil: a municipal analysis with cross-state validation, Journal of The Royal Society Interface 23 (241) (2026) 20260438. arXiv:https://royalsocietypublishing.org/rsif/article-pdf/doi/10.1098/rsif.2026.0438/6159915/rsif.2026.0438.pdf, doi: 10.1098/rsif.2026.0438. URL 10.1098/rsif.2026.0438

[13] W. G. van Panhuis, M. Choisy, X. Xiong, N. S. Chok, P. Akarasewi, S. Iamsirithaworn, S. K. Lam, C. K. Chong, F. C. Lam, B. Phommasak, P. Vongphrachanh, K. Bouaphanh, H. Rekol, N. T. Hien, P. Q. Thai, T. N. Duong, J.-H. Chuang, Y.-L. Liu, L.-C. Ng, Y. Shi, E. A. Tayag, V. G. Roque, L. L. L. Suy, R. G. Jarman, R. V. Gibbons, J. M. S. Velasco, I.-K. Yoon, D. S. Burke, D. A. T. Cummings, Region-wide synchrony and traveling waves of dengue across eight countries in southeast asia, Proceedings of the National Academy of Sciences 112 (2015) 13069–13074.

[14] Y. Chen, Y. Xu, L. Wang, Y. Liang, N. Li, J. Lourenço, Y. Yang, Q. Lin, L. Wang, H. Zhao, B. Cazelles, H. Song, Z. Liu, Z. Wang, O. J. Brady, S. Cauchemez, H. Tian, Indian ocean temperature anomalies predict long-term global dengue trends, Science 384 (6696) (2024) 639–646. arXiv:https://www.science.org/doi/pdf/10.1126/science.adj4427, doi:10.1126/science.adj4427. URL https://www.science.org/doi/abs/10.1126/science.adj4427

[15] C. Barcellos, R. Lowe, Expansion of the dengue transmission area in brazil: the role of climate and cities, Tropical Medicine & International Health 19 (2) (2014) 159–168. arXiv:https://onlinelibrary.wiley.com/doi/pdf/10.1111/tmi.12227, 10.1111/tmi.12227. URL https://onlinelibrary.wiley.com/doi/abs/10.1111/tmi.12227

[16] C. Barcellos, V. Matos, R. M. Lana, R. Lowe, Climate change, thermal anomalies, and the recent progression of dengue in brazil, Scientific Reports 14 (2024) 5948.

[17] X. Chen, P. Moraga, Dengue forecasting and outbreak detection in brazil using lstm: integrating human mobility and climate factors, Infectious Disease Modelling 11 (1) (2026) 338–354. doi: 10.1016/j.idm.2025.11.002. URL https://www.sciencedirect.com/science/article/pii/S2468042725001150

[18] G. Pisaneschi, P. Manfredi, A. Landi, N. Stollenwerk, M. Aguiar, When few mosquitoes are enough: Dengue outbreaks in non-endemic areas, One Health 22 (2026) 101308. doi: 10.1016/j.onehlt.2025.101308. URL 10.1016/j.onehlt.2025.101308

[19] W. M. de Souza, S. C. Weaver, Effects of climate change and human activities on vector-borne diseases, Nature Reviews Microbiology 22 (2024) 476–491.

[20] M. U. G. Kraemer, R. C. R. Jr, O. J. Brady, J. P. Messina, M. Gilbert, D. M. Pigott, D. Yi, K. Johnson, L. Earl, L. B. Marczak, S. Shirude, N. D. Weaver, D. Bisanzio, T. A. Perkins, S. Lai, X. Lu, P. Jones, G. E. Coelho, R. G. Carvalho, W. V. Bortel, C. Marsboom, G. Hendrickx, F. Schaffner, C. G. Moore, H. H. Nax, L. Bengtsson, E. Wetter, A. J. Tatem, J. S. Brownstein, D. L. Smith, L. Lambrechts, S. Cauchemez, C. Linard, N. R. Faria, O. G. Pybus, T. W. Scott, Q. Liu, H. Yu, G. R. W. Wint, S. I. Hay, N. Golding, Past and future spread of the arbovirus vectors aedes aegypti and aedes albopictus, Nature Microbiology 4 (2019) 854–863.

[21] M. Aguiar, V. Anam, K. B. Blyuss, C. D. S. Estadilla, B. V. Guerrero, D. Knopoff, B. W. Kooi, A. K. Srivastav, V. Steindorf, N. Stollenwerk, Mathematical models for dengue fever epidemiology: A 10-year systematic review, Physics of Life Reviews 40 (2022) 65–92.

[22] L. Picinini Freitas, D. A. da Cruz Ferreira, R. M. Lana, D. C. P. Câmara, T. P. Portella, M. S. Carvalho, A. S. Gouveia, I. F. de Almeida, E. C. Araujo, L. B. Vacaro, F. Ganem, O. G. Cruz, F. C. Coelho, C. T. Codeço, L. M. Carvalho, L. S. Bastos, A statistical model for forecasting probabilistic epidemic bands for dengue cases in brazil, Infectious Disease Modelling 10 (4) (2025) 1479–1487. 10.1016/j.idm.2025.07.014. URL https://www.sciencedirect.com/science/article/pii/S2468042725000739

[23] V. Steindorf, H. M. K. B., N. Stollenwerk, A. Cevidanes, J. F. Barandika, P. Vazquez, A. L. García-Pérez, M. Aguiar, Forecasting invasive mosquito abundance in the basque country, spain using machine learning techniques, Parasites & Vectors 18 (2025) 109.

[24] E. C. Araujo, L. M. Carvalho, F. Ganem, L. B. Vacaro, L. S. Bastos, L. P. Freitas, I. F. de Almeida, M. Bastos, R. Alencar, L. Bianchi, R. Capellán, X. Chen, O. Cruz, A. Cunha, H. K. Das, C. Fletcher, R. M. Lana, R. Lowe, D. Lührsen, G. Moirano, P. Moraga, L. M. Stolerman, F. Valente, C. T. Codeço, F. C. Coelho, Leveraging probabilistic forecasts for dengue preparedness and control: The 2024 dengue forecasting sprint in brazil, Proceedings of the National Academy of Sciences 123 (7) (2026) e2508989123. arXiv:https://www.pnas.org/doi/pdf/10.1073/pnas.2508989123, doi:10.1073/pnas.2508989123. URL https://www.pnas.org/doi/abs/10.1073/pnas.2508989123

[25] J. M. F. da Costa, A. C. Costa, C. da Silva Silveira, S. T. N. Gonçalves, A. D. M. Junior, L. P. de Góes Cavalcanti, Forecasting and early warning systems for dengue outbreaks: Updated narrative review, Revista da Sociedade Brasileira de Medicina Tropical 59 (2026). 10.1590/0037-8682-0429-2025.

[26] R. Lowe, T. C. Bailey, D. B. Stephenson, R. J. Graham, C. A. Coelho, M. Sá Carvalho, C. Barcellos, Spatio-temporal modelling of climate-sensitive disease risk: Towards an early warning system for dengue in brazil, Computers & Geosciences 37 (3) (2011) 371–381, geoinformatics for Environmental Surveillance. 10.1016/j.cageo.2010.01.008. URL https://www.sciencedirect.com/science/article/pii/S0098300410001445

[27] K. Roster, C. Connaughton, F. A. Rodrigues, Machine-learning–based forecasting of dengue fever in brazilian cities using epidemiologic and meteorological variables, American Journal of Epidemiology 191 (10) (2022) 1803–1812. arXiv:https://academic.oup.com/aje/article-pdf/191/10/1803/46129839/kwac090.pdf, doi:10.1093/aje/kwac090. URL 10.1093/aje/kwac090

[28] X. Chen, P. Moraga, Assessing dengue forecasting methods: a comparative study of statistical models and machine learning techniques in rio de janeiro, brazil, Tropical Medicine and Health 53 (52) (2025). doi:10.1186/s41182-025-00723-7.

[29] P. Suttirat, S. Chadsuthi, S. Aekthong, J. Rocklöv, D. J. Bicout, P. Haddawy, M. S. Yin, S. Lawpoolsri, C. Modchang, Machine learning reveals temperature as a key predictor of dengue risk across thailand’s provinces: A 20-year analysis, PLOS Neglected Tropical Diseases 20 (7) (2026) 1–24. doi:10.1371/journal.pntd.0014590. URL 10.1371/journal.pntd.0014590

[30] E. Finch, C. chen Chang, A. Kucharski, S. Sim, L.-C. Ng, R. Lowe, Climate variation and serotype competition drive dengue outbreak dynamics in singapore, Nature Communications 16 (11364) (2025). doi:10.1038/s41467-025-66411-6.

[31] L. E. Charles, T. Edwards, C. Phillips, Environmental and epidemiological drivers of dengue forecasting across heterogeneous transmission settings in Brazil and Panama, One Health 23 (2026) 101563. doi:10.1016/j.onehlt.2026.101563. URL 10.1016/j.onehlt.2026.101563

[32] S. T. da Silva, E. C. Gabrick, P. R. Protachevicz, K. C. Iarosz, I. L. Caldas, A. M. Batista, J. Kurths, When climate variables improve the dengue forecasting: a machine learning approach, The European Physical Journal Special Topics 234 (2025) 555–569.

[33] M. Al Bannoud, J. L. Mendes, R. S. Sacay, T. D. Martins, I. R. A. P. Bresolin, J. B. Lourenço, Machine learning forecasting of dengue in São Paulo using virtual data augmentation and urban incident predictors: Addressing the exceptional surge of cases in 2024, Acta Tropica 275 (2026) 107992. doi:10.1016/j.actatropica.2026.107992. URL 10.1016/j.actatropica.2026.107992

[34] W. S. Hart, J. W. Hurrell, A. R. Kaye, M. Chand, M. J. Keeling, R. N. Thompson, Climate variability amplifies the need for vector-borne disease outbreak preparedness, Proceedings of the National Academy of Sciences 122 (34) (2025) e2507311122. arXiv:https://www.pnas.org/doi/pdf/10.1073/pnas.2507311122, doi:10.1073/pnas.2507311122. URL https://www.pnas.org/doi/abs/10.1073/pnas.2507311122

[35] D. A. Tuan, Causal and spatiotemporal deep learning for dengue forecasting and extreme outbreak risk under climate variability: a framework from vietnam, International Journal of Biometeorology 70 (97) (2026). doi:10.1007/s00484-026-03151-2.

[36] R. Gurgel-Gonçalves, W. K. de Oliveira, J. Croda, The greatest dengue epidemic in brazil: Surveillance, prevention, and control, Revista da Sociedade Brasileira de Medicina Tropical 57 (2024). doi:10.1590/0037-8682-0113-2024.

[37] C. D. F. de Souza, R. P. de Souza Nascimento, M. Bezerra-Santos, A. da Costa Armstrong, O. V. Gomes, J. M. Nicácio, J. V. J. S. Júnior, R. F. do Carmo, Space-time dynamics of the dengue epidemic in brazil, 2024: an insight for decision making, BMC Infectious Diseases 24 (1056) (2024). doi:10.1186/s12879-024-09813-z.

[38] A. S. Queiroga, D. A. M. Barbosa, T. de Lima Campos, A. V. Schwarzbold, A. M. Siqueira, R. S. Salvato, G. L. Wallau, Severe dengue–related deaths in the elderly population soared in southern brazil in 2024, IJID Regions 14 (2025) 100577. 10.1016/j.ijregi.2025.100577. URL https://www.sciencedirect.com/science/article/pii/S2772707625000128

[39] C. Codeco, F. Coelho, O. Cruz, S. Oliveira, T. Castro, L. Bastos, Infodengue: A nowcasting system for the surveillance of arboviruses in brazil, Revue d’Épidémiologie et de Santé Publique 66 (2018) S386.

[40] IBGE, https://www.ibge.gov.br/estatisticas/sociais/saude/22827-censo-demografico-2022.html, IBGE (2022).

[41] C. C. C. Service, Era5 hourly data on single levels from 1940 to present. copernicus climate change service (c3s) climate data store (cds). (2023). 10.24381/cds.adbb2d47.

[42] IBGE, Malha municipal. availabe on https://www.ibge.gov.br/geociencias/organizacao-doterritorio/malhas-territoriais/, IBGE 66 (2024).

[43] S. Nag Chowdhury, A. Ray, S. K. Dana, D. Ghosh, Extreme events in dynamical systems and random walkers: A review, Physics Reports 966 (2022) 1–52, extreme events in dynamical systems and random walkers: A review. 10.1016/j.physrep.2022.04.001. URL https://www.sciencedirect.com/science/article/pii/S0370157322001144

[44] N. Marwan, J. Kurths, Complex network based techniques to identify extreme events and (sudden) transitions in spatio-temporal systems, Chaos: An Interdisciplinary Journal of Nonlinear Science 25 (9) (2015) 097609. arXiv:https://pubs.aip.org/aip/cha/article-pdf/doi/10.1063/1.4916924/13686171/097609_1_online.pdf, doi:10.1063/1.4916924. URL 10.1063/1.4916924

